# Laboratory Pathway Attrition Between NAAT-Based Tuberculosis Detection and First-Line Line Probe Assay Testing: A Retrospective Analysis

**DOI:** 10.64898/2026.12.10.26370190

**Authors:** Zeeshan Sidiq, Ankita Anand, Kaushal Kumar Dwivedi, Sanjay Rajpal, Kamal Kishore Chopra

**Affiliations:** New Delhi Tuberculosis Centre, JLN Marg, Delhi Gate, New Delhi, Delhi, India Delhi, Delhi, India

**Author notes:** Corresponding author, Zeeshan Sidiq, Intermediate Reference Laboratory for Tuberculosis, New Delhi Tuberculosis Centre, JLN Marg, Delhi Gate, New Delhi, Delhi, India.

**Keywords:** Tuberculosis, nucleic acid amplification test, line probe assay, drug susceptibility testing, smear-negative, laboratory pathway, diagnostic attrition

## Abstract

**Background:** Nucleic acid amplification tests (NAATs) can detect Mycobacterium tuberculosis at lower bacillary loads than smear microscopy, but downstream first-line line probe assay (LPA) testing may still depend on smear positivity or culture recovery. We quantified progression from NAAT positivity to first-line LPA in a routine reference-laboratory pathway.

**Methods:** We retrospectively evaluated pulmonary specimens that were positive for *M. tuberculosis* complex by GeneXpert or Truenat at peripheral tuberculosis diagnostic centres and referred to the Intermediate Reference Laboratory, New Delhi Tuberculosis Centre, from 1 January to 30 June 2026. At the IRL, specimens underwent fluorescent smear microscopy; smear-positive specimens proceeded directly to GenoType MTBDRplus, whereas smear-negative specimens underwent MGIT 960 culture before LPA.

**Results:** Of 8,259 NAAT-positive specimens, 4,131 (50.0%) were smear-positive and proceeded directly to LPA. Among 4,128 smear-negative specimens, 1,086 (26.3%) were culture-positive for *M. tuberculosis* and subsequently underwent LPA. The remaining 3,042 (73.7%) did not yield a positive MTB culture: 2,861 were culture-negative, 153 were contaminated, and 28 yielded non-tuberculous mycobacteria. Overall, 5,217 specimens (63.2%) underwent first-line LPA and 3,042 (36.8%) did not. Among the 5,217 specimens tested by LPA, 5,130 (98.3%) yielded valid results, while 73 (1.4%) were reported as MTB not detected and 14 (0.3%) had indeterminate results.

**Conclusions:** More than one-third of NAAT-positive pulmonary specimens did not reach first-line LPA through the existing laboratory pathway, with attrition concentrated among smear-negative specimens that depended on culture recovery. Prospective evaluation of molecular resistance-testing approaches that can generate reliable first-line resistance information directly from low-bacillary-load NAAT-positive specimens is warranted.

## Introduction

The increasing use of nucleic acid amplification tests (NAATs) as the initial diagnostic test for tuberculosis (TB) has changed the laboratory diagnostic pathway. Compared with smear microscopy, NAATs can detect Mycobacterium tuberculosis in specimens with lower bacillary loads, including smear-negative specimens. As NAAT-based diagnosis becomes increasingly integrated into routine TB services, downstream drug susceptibility testing (DST) pathways must accommodate this broader range of bacillary burden.

Line probe assays (LPAs) are widely used for rapid molecular detection of resistance to first-line and second-line anti-tuberculosis drugs. Direct LPA, however, is dependent on the amount of mycobacterial DNA available in the specimen. In laboratory algorithms that perform direct first-line LPA on smear-positive specimens, smear-negative specimens generally require culture before LPA. A specimen may therefore be positive by NAAT but unable to enter the direct LPA pathway because of insufficient bacillary load.

This creates a pathway-level problem rather than simply an assay-level one. If a NAAT-positive, smear-negative specimen subsequently fails to yield *M. tuberculosis* in culture, it cannot proceed to first-line LPA through the existing culture-dependent route. The magnitude of this attrition among routinely referred NAAT-positive specimens has not been well described.

We therefore evaluated the laboratory pathway from NAAT positivity to first-line LPA among pulmonary specimens referred to an Intermediate Reference Laboratory (IRL). The primary objective was to quantify the proportion of NAAT-positive specimens that progressed to LPA and identify the stage at which specimens were lost from the existing pathway.

## Materials and Methods

### Study design and setting

We conducted a retrospective, laboratory-based observational study at the Intermediate Reference Laboratory of the New Delhi Tuberculosis Centre, Delhi, India, covering the period from 1 January to 30 June 2026.

The study evaluated the routine laboratory pathway followed by pulmonary specimens that tested positive for *M. tuberculosis* complex by NAAT at peripheral TB diagnostic centres and were subsequently referred to the IRL for first-line LPA. Laboratory procedures were performed by trained personnel according to validated standard operating procedures, manufacturer instructions, and applicable national and World Health Organization (WHO) recommendations within the laboratory’s established quality-management system.

### Study population

We included pulmonary specimens from presumptive TB patients that were positive for *M. tuberculosis* by GeneXpert or Truenat at peripheral TB diagnostic centres and were referred to the IRL for first-line LPA during the study period.

### Specimen processing and laboratory testing

On receipt at the IRL, specimens underwent digestion, decontamination, and concentration. The processed specimen was examined by Auramine-O fluorescent smear microscopy. Smear-positive specimens proceeded directly to first-line LPA. Smear-negative specimens underwent liquid mycobacterial culture using the BD BACTEC MGIT 960 system.

Culture-positive specimens subsequently underwent first-line molecular DST using the GenoType MTBDRplus assay, which detects *M. tuberculosis* complex and genetic markers associated with rifampicin and isoniazid resistance. LPA testing, interpretation, and reporting were performed in accordance with manufacturer instructions and standardized laboratory procedures.

### Data collection and laboratory pathway

All eligible specimens received during the study period were identified from laboratory records. For each specimen, the NAAT result and platform used at the referring centre were recorded. Specimens were then followed through smear microscopy and, where applicable, culture to determine whether first-line LPA was ultimately performed.

Specimens were categorized into three pathway groups: (1) smear-positive specimens proceeding directly to first-line LPA; (2) smear-negative specimens with subsequent *M. tuberculosis* culture positivity proceeding to LPA; and (3) smear-negative specimens without positive *M. tuberculosis* culture recovery and therefore unable to undergo first-line LPA through the existing pathway.

### Study outcomes

The primary outcome was the proportion of NAAT-positive specimens that progressed to first-line LPA through the existing laboratory pathway. Secondary outcomes were the proportion of NAAT-positive specimens that were smear-positive; the proportion of NAAT-positive, smear-negative specimens that subsequently yielded a positive *M. tuberculosis* culture; the proportion of NAAT-positive specimens that did not progress to LPA; and attrition at each stage of the laboratory pathway. Laboratory pathway attrition was defined as failure of a NAAT-positive specimen to progress to first-line LPA through the existing pathway.

### Statistical analysis

Data were summarized descriptively as frequencies and percentages. Percentages for smear status and overall LPA progression were calculated using all NAAT-positive specimens as the denominator. Culture outcomes were calculated among smear-negative specimens, and LPA-result proportions were calculated among specimens that underwent LPA. No inferential statistical testing was performed because the objective was to describe pathway progression and quantify attrition.

## Results

### Specimen progression through the laboratory pathway

During the study period, 8,259 NAAT-positive pulmonary specimens referred from peripheral TB diagnostic centres were evaluated for progression through the first-line molecular DST pathway.

Of these, 4,131 (50.0%) were smear-positive and proceeded directly to first-line LPA. The remaining 4,128 (50.0%) were smear-negative and underwent mycobacterial culture. Among smear-negative specimens, 1,086 (26.3%) yielded *M. tuberculosis* in culture and subsequently underwent LPA. The remaining 3,042 (73.7%) did not yield a positive *M. tuberculosis* culture and therefore did not proceed to first-line LPA through the existing pathway. These comprised 2,861 culture-negative specimens, 153 contaminated cultures, and 28 specimens in which non-tuberculous mycobacteria were identified.

Overall, 5,217 of 8,259 NAAT-positive specimens (63.2%) underwent first-line LPA, while 3,042 (36.8%) did not. Among the 5,217 specimens tested by LPA, 5,130 (98.3%) yielded valid results, while 73 (1.4%) were reported as MTB not detected and 14 (0.3%) had indeterminate results. Thus, 5,130 of all 8,259 NAAT-positive specimens (62.1%) ultimately yielded a valid first-line LPA result.

**Figure 1.**
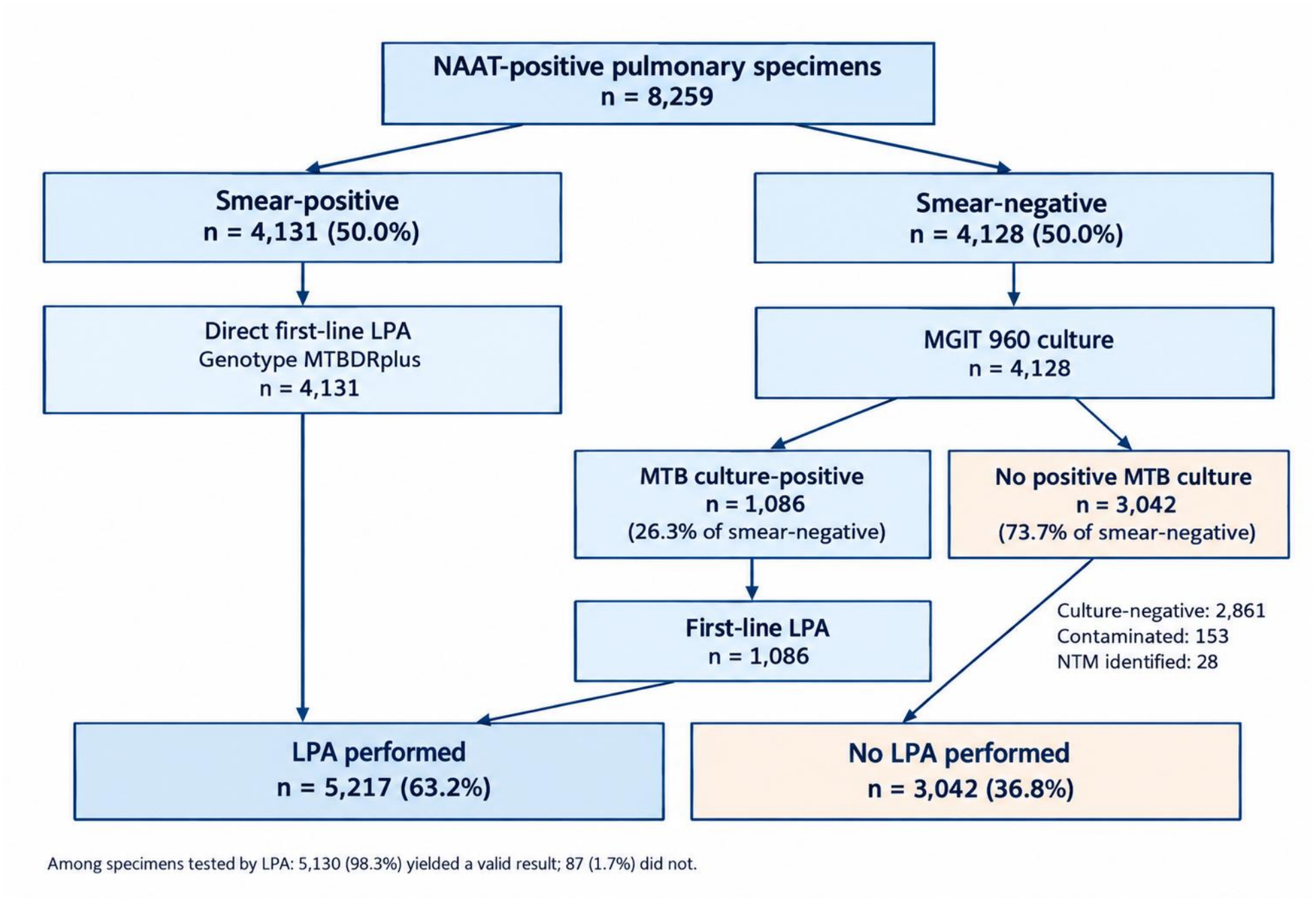
Progression of NAAT-positive pulmonary specimens through the first-line LPA pathway. Percentages for smear status and overall LPA progression use all NAAT-positive specimens as the denominator; culture outcomes use smear-negative specimens as the denominator.

**Table 1.** Distribution of specimens through the laboratory pathway.

| **Laboratory outcome** | **n** | **% of relevant group** |
|---|---|---|
| NAAT-positive specimens | 8,259 | 100 |
| Smear-positive | 4,131 | 50.0* |
| Smear-negative | 4,128 | 50.0* |
| Culture-positive for *M. tuberculosis* | 1,086 | 26.3† |
| Culture-negative | 2,861 | 69.3† |
| Contaminated | 153 | 3.7† |
| NTM identified | 28 | 0.7† |
| LPA performed | 5,217 | 63.2* |
| No LPA performed | 3,042 | 36.8* |
| Valid LPA result | 5,130 | 98.3‡ |
| No valid LPA result | 87 | 1.7‡ |

\* Percentage of all NAAT-positive specimens; † percentage of smear-negative specimens; ‡ percentage of specimens that underwent LPA. NTM, non-tuberculous mycobacteria; LPA, line probe assay.

## Discussion

In this routine reference-laboratory pathway, 36.8% of NAAT-positive pulmonary specimens did not progress to first-line LPA. Attrition was concentrated among smear-negative specimens: only 1,086 of 4,128 (26.3%) yielded *M. tuberculosis* in culture and therefore entered the LPA pathway. The principal finding is consequently not a failure of NAAT to detect TB or of LPA after testing, but a mismatch between the sensitivity of the upstream diagnostic test and the specimen requirements of the downstream first-line LPA pathway.

This distinction is important when interpreting the finding. The study quantified progression to GenoType MTBDRplus, which detects *M. tuberculosis* complex and genetic markers associated with rifampicin and isoniazid resistance. The observed 36.8% gap should therefore be interpreted specifically as failure to progress to first-line LPA through this laboratory pathway. The study did not assess resistance testing outside this pathway or patient-level treatment decisions.

The observed attrition is biologically and operationally plausible. NAATs can detect *M. tuberculosis* at bacillary burdens below those readily detected by smear microscopy, while direct LPA performance is more dependent on the amount of mycobacterial material available in the specimen. WHO guidance supports rapid molecular testing as the initial diagnostic approach for pulmonary TB, and previous studies have demonstrated lower LPA yield or higher frequencies of non-actionable results in smear-negative specimens (1-4). Our analysis extends this evidence from assay performance to the diagnostic pathway itself: a specimen can be sufficiently positive for molecular TB detection while still being unable to proceed directly to LPA.

Culture currently provides a bridge for these smear-negative specimens. In our study, however, only 26.3% of the smear-negative group yielded *M. tuberculosis* in culture and proceeded to LPA. Culture remains essential for several aspects of TB laboratory diagnosis and DST, but when positive culture recovery is required before first-line LPA after molecular TB detection, the pathway becomes dependent on recovery of viable organisms. Culture-negative, contaminated, or NTM-yielding specimens therefore fall outside this particular route to first-line LPA.

One approach to reducing this gap is to make greater use of molecular material generated during the initial diagnostic process. Indian studies have demonstrated the feasibility of using Trueprep/Truenat-extracted DNA for subsequent LPA, including multicentric evaluation across reference laboratories (5,6). These studies suggest that DNA generated during the initial NAAT need not necessarily be discarded. However, downstream LPA remains dependent on the amount of *M. tuberculosis* DNA available, so transfer of NAAT-derived DNA may not fully resolve the challenge in the lowest-burden specimens.

Targeted next-generation sequencing (tNGS) is another potential strategy because it can interrogate multiple resistance-associated genomic regions from a single specimen and has been evaluated directly from sputum (1,7,8). Its performance nevertheless remains influenced by mycobacterial DNA concentration, and low-burden specimens may still be challenging (9). The relevant question is therefore not simply whether tNGS can provide broader resistance information, but whether it can do so reliably in the smear-negative, NAAT-positive population that accounts for most of the attrition observed here.

Open-platform real-time PCR may also be relevant as a future direct-from-specimen molecular approach. An Indian analytical study demonstrated a multi-target open real-time PCR configuration for detection of *M. tuberculosis* complex, selected non-tuberculous mycobacteria, and rifampicin- and isoniazid-associated resistance targets using well-characterized culture isolates (10). This establishes proof of principle for simultaneous detection and selected resistance-target analysis, but it does not demonstrate performance in direct, low-bacillary-load clinical specimens. Similarly, the multicentric evaluation of QuantiPlus MTB FAST supports open-platform real-time PCR for TB detection but not for first-line DST, and should therefore be interpreted as evidence of platform feasibility rather than as a replacement for LPA (11).

Taken together, the findings suggest that the central problem is one of matching the downstream resistance-testing method to the bacillary burden of specimens identified by the initial diagnostic test. Future studies should therefore evaluate whether resistance testing can be moved closer to the initial NAAT using molecular approaches capable of generating reliable results directly from NAAT-positive specimens without requiring smear positivity or culture recovery as an obligatory intermediate step.

### Strengths and limitations

The study evaluated a large number of NAAT-positive pulmonary specimens in a routine reference-laboratory setting and followed them through successive stages of smear microscopy, culture, and first-line LPA. This pathway-level design captures attrition that may not be evident in diagnostic-accuracy studies restricted to specimens that have already reached the index assay.

Several limitations should be considered. First, this was a single-centre laboratory-based analysis, and the findings may not be directly generalizable to laboratories with different referral patterns, workloads, or diagnostic algorithms. Second, the study did not include historical data and therefore cannot determine whether the observed attrition has changed over time. Third, laboratory progression rather than patient-level outcomes was assessed; the analysis therefore cannot determine whether failure to reach LPA altered treatment decisions, delayed regimen modification, or affected clinical outcomes. Finally, no alternative molecular DST strategy was prospectively evaluated. The potential roles of NAAT-derived DNA, targeted sequencing, and open-platform real-time PCR therefore remain hypotheses requiring direct clinical and operational evaluation.

## Conclusion

In this routine reference-laboratory pathway, more than one-third of NAAT-positive pulmonary specimens did not progress to first-line LPA. The major point of attrition occurred among smear-negative specimens that depended on positive culture recovery before LPA could be performed.

The finding identifies a specific gap between sensitive molecular detection of TB and access to first-line LPA-based resistance testing.

Future studies should evaluate molecular DST approaches capable of providing reliable resistance results directly from NAAT-positive specimens across a range of bacillary burdens, including the smear-negative specimens that currently fail to reach LPA. Targeted sequencing and appropriately validated open real-time PCR-based approaches warrant prospective evaluation, but their performance in the low-bacillary-load clinical specimens that constitute the principal pathway gap must first be established.

## Data Availability

All data produced in the present study are available upon reasonable request to the authors

## Ethics approval

Ethical review was waived by the Institutional Ethics Committee, New Delhi Tuberculosis Centre, Delhi (IEC Reference No. ECR/1264/Inst/DL/2019/RR-24; Date: 9/12/2026).

---

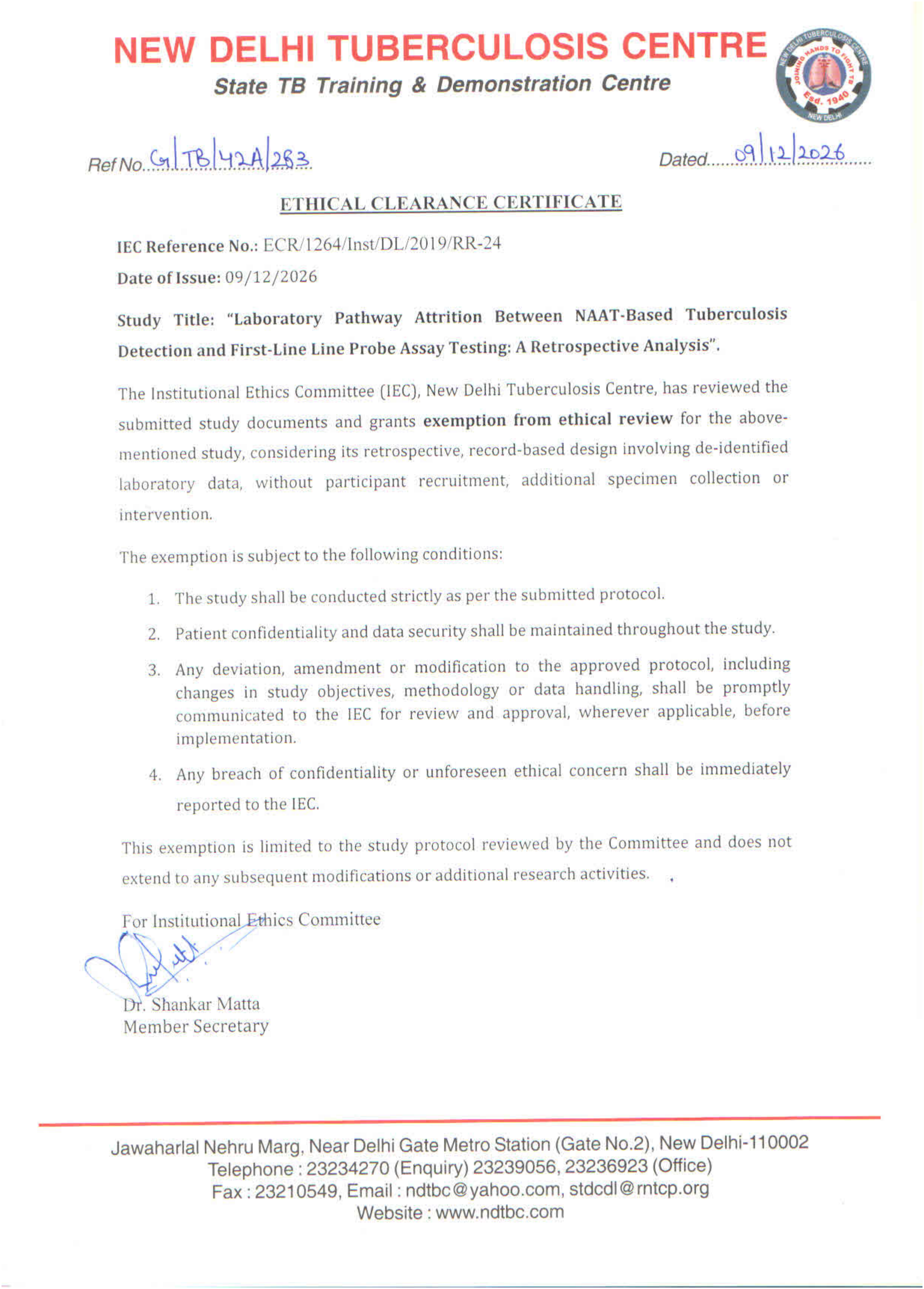

